# Geographical Mismatch Between ART Service Utilization and Residential Catchment Areas in Malawi: A Retrospective Analysis of 13 Health Facilities

**DOI:** 10.64898/2026.12.02.26369443

**Authors:** Tara Kerin, Kelvin T. Balakasi, Isabella Robson, Jeffrey W. Imai-Eaton, Nathaniel J. Henry, Sam Phiri, Tiwonge Chimpandule, Stephen Macheso, Kathryn Dovel

## Abstract

**Introduction:** Health system planning, including for HIV services, requires information about proximity to and preferences for accessing health services. Anecdotally, substantial proportions of HIV antiretroviral therapy (ART) clients do not attend nearest available services, but quantitative evidence is sparse.

**Methods:** We reviewed medical records of visits that occurred between July 2022-June 2024 from 13 health facilities in Malawi for ART clients aged ≥15 years to assess proportions and correlates of clients living outside the facility catchment area where they accessed HIV services. We defined facility catchment area as the geographically bounded area for which a health facility is responsible for planning, outreach, and commodities/other resources. We compared clients with a documented adverse HIV outcome to the general ART cohort without adverse outcomes. Adverse HIV-outcomes were high viral load (≥1,000 copies/mL; HVL), treatment interruption (≥28 days late; IIT), or new HIV diagnosis (NHIV+). We reviewed all clients with an adverse HIV outcome during the designated time and, for remaining ART clients, the first 350 clients per facility recently seen at ART refill appointments. We abstracted data on age, sex, and residence from clinical registers. We examined associations between residence location, outcome category and client characteristics using Poisson regression.

**Results:** Among 31,105 abstracted ART client records, the median age was 38 years (IQR 30–46), 63% were female, and 45% accessed care at rural facilities. 23% of clients lived outside their facility catchment area and 15% lived more than one hour travel time outside catchment area (“far outside”). Clients with adverse outcomes were around 20% less likely than general ART clients to live outside-catchment (aRR 0.73–0.89) and about 30% less likely to live far outside-catchment (aRR 0.68–0.71). Clients accessing services at rural facilities, older, and male, were all associated with living outside- and far outside-catchment for most client types.

**Conclusions:** Nearly one-quarter of all ART clients lived outside their facility catchment area and 15% lived far outside. Clients with adverse HIV-outcomes were less likely to live outside-catchment.

## Introduction

Delivering HIV services in Malawi, as elsewhere and for other health needs, occurs through health facilities that are presumed to serve the local community. The assumption that clients attend their local health facility is rarely tested. While anecdotally this isn’t always the case, systematic data are limited on what proportion of HIV-service clients reside in facility catchments(1–3). Clients’ residence shapes program implementation; many outreach interventions for persons experiencing adverse treatment outcomes require health care workers to reach clients where they live.

Multiple factors influence why ART clients may seek services away from their home, including convenience, perceptions of service quality, or avoiding unwanted disclosure and stigma within their community(4). Modeled estimates from Lilongwe, Malawi suggested that a third of ART clients accessing city facilities in the district resided in surrounding districts(5). In Tanzania, nearly 50% of ART clients knew of a closer facility but chose to travel further away for routine ART services(2). Across Africa, clients experiencing adverse HIV-outcomes may be more likely to live far from the health facilities they use(6).

This brief report characterizes residency patterns of clients accessing HIV care at 13 health facilities in Malawi, comparing clients with adverse HIV-outcomes to general ART clients.

## Methods

### Study Design and Population

We conducted a retrospective review of HIV medical record data from 13 health facilities in seven districts of Malawi. Facilities were purposively selected based on prevalence of adverse outcomes among ART clients. All facilities were supported by Partners in Hope, an implementing partner. Facilities varied in facility type—public health centers (8/13); public hospitals (3/13); mission-supported hospitals (2/13)— and by region—Northern (2/13); Central (6/13) and Southern (5/13) regions of Malawi. Client record eligibility criteria were: (1) age ≥15 years; (2) documented ART client status at a participating facility; and (3) received HIV services between July 2022 and June 2024.

### Data Collection

Data were collected between August 2024 and January 2025 by research assistants who digitized eligible medical records. We defined two client populations for review: (1) Clients experiencing an adverse HIV outcome between July 2022 and June 2024, defined as: new HIV diagnosis (NHIV+); interruption in treatment (IIT; defined as ≥28 days late for a scheduled ART appointment); or high viral load (HVL; ≥1,000 copies/mL), and (2) General ART clients without adverse events. For the latter, we reviewed the 350 client ART refill appointments attended from June 2024. Data were anonymously extracted from eligible client records on services received, location of residence, age and sex.

The study was approved by the National Health Sciences Research Committee (Protocol #24/02/4373).

### Defining facility catchment and client residence

Primary outcomes of interest were client residence location, including: 1) clients living outside-catchment area of the facility where they received services, and 2) clients living more than a one-hour journey by bicycle from the facility catchment’s border as defined by community health care workers. (hereafter “far outside-catchment”). To define catchments, facility in-charge provided a list of Group Village Heads (GVH) within their facility catchment area. GVHs are clusters of villages and the most stable granular administrative unit. Research assistants worked with community health workers at each facility to link residence location to established administrative units (District, Traditional Authority, and GVH).

For any client whose GVH was outside the facility catchment list, we standardized GVH names against the 2018 National Statistical Office (NSO) census and matched residence to corresponding GVHs and facility catchment areas. Unmatched GVHs underwent manual review through string-matching, then district- and region-wide village searches to resolve possible cross-district misclassification near district boundaries. Remaining cases resolved were by facility leadership teams.

To identify clients living far outside-catchment area, research assistants worked with community health workers responsible for tracing clients to create a categorical variable only for those identified as outside-catchment area (less than one hour; greater than one hour; unknown travel distance via bicycle from their health facility). Other variables of interest were HIV outcome cohort (general ART cohort, new HIV+, IIT, or unsuppressed VL), age, sex, and facility location (urban, peri-urban, rural), as defined by implementing partners.

### Analysis

We use descriptive statistics to characterize prevalence of living outside catchment area by HIV outcome cohort. Clients with multiple adverse outcomes were counted in each applicable category. Unadjusted and adjusted Poisson regression models were used to examine associations between out-of-catchment residence and outcome group, and between residence and characteristics within each outcome group (age, sex, facility location). Data was analyzed using R (4.4.2)(7).

## Results

A total of 32,226 clients who sought HIV services between June 2022 and June 2024 were eligible. 31,105 (97%) had complete residency location classifications and were included in the analysis. 526/2625 clients at one urban facility were dropped for poor-quality residence data, and three urban/peri-urban facilities lacked residence data for IIT, HVL, or NHIV+ because stop-work orders truncated data collection (Figure 1). Among the sample, 4,273 (14%) were general ART client group, and 26,832 (86%) were clients experiencing adverse HIV outcomes, of whom 4,939 were NHIV+, 10,778 IIT, and 11,115 HVL (Table 1). The median age was 38 years (IQR 30–46) and 63% were female, with age, sex, and urban attendance (overall 17%) varying by cohort (Table 1).

**Figure 1.**
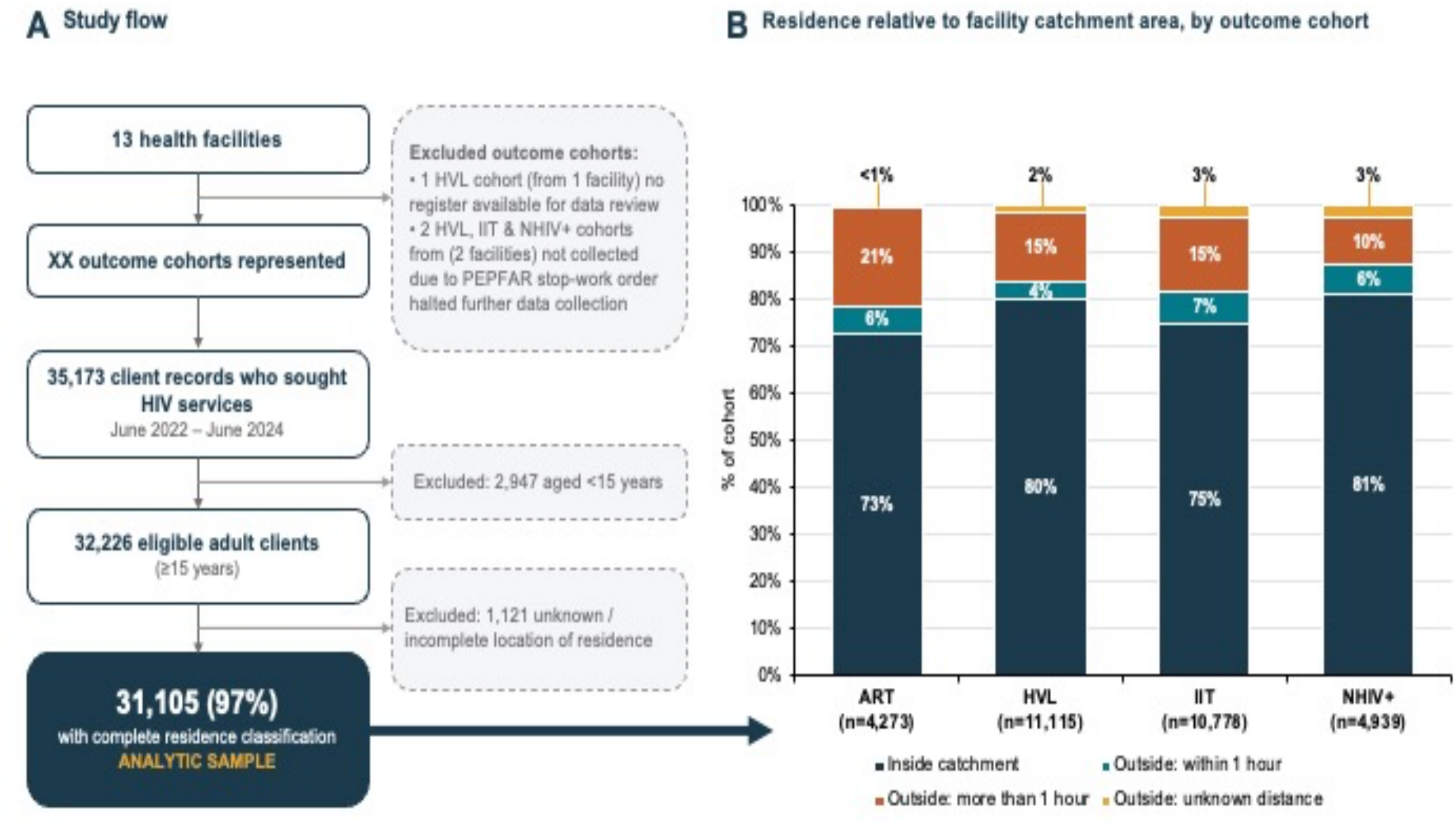
Study flow (A) and distribution of residence relative to the facility catchment area, by outcome cohort (B). ART, general ART cohort; HVL, high (unsuppressed) viral load; IIT, interruption in treatment NHIV+, new HIV diagnosis.

**Table 1:** Age, Sex, Facility Location, and Catchment by HIV Outcome Cohort.

| **Demographics of Client Sample** | **Total<br>N=31105** | **ART<br>N=4273** | **HVL<br>N=11115** | **IIT<br>N=10778** | **New HIV+<br>N=4939** |
|  | **N (%)** | **N (%)** | **N (%)** | **N (%)** | **N (%)** |
|---|---|---|---|---|---|
| Age (Median, IQR) | 38 [30, 46] | 41 [32, 49] | 41 [33, 49] | 37 [29, 45] | 31 [25, 39] |
| Age (Groups) |  |  |  |  |  |
| 15-24 | 4002 (13) | 427 (10) | 1076 (10) | 1373 (13) | 1126 (23) |
| 25-49 | 21573 (69) | 2835 (66) | 7400 (67) | 7858 (73) | 3480 (70) |
| 50 and over | 5530 (18) | 1011 (24) | 2639 (24) | 1547 (14) | 333 (7) |
| Sex |  |  |  |  |  |
| Female | 19635 (63) | 2839 (66) | 7283 (66) | 6413 (60) | 3100 (63) |
| Male | 11470 (37) | 1434 (34) | 3832 (34) | 4365 (40) | 1839 (37) |
| **Facility location** |  |  |  |  |  |
| Rural | 13930 (45) | 1972 (46) | 5362 (48) | 5187 (48) | 1409 (28) |
| Peri-Urban | 12006 (39) | 1628 (38) | 3589 (32) | 5222 (48) | 1567 (32) |
| Urban | 5169 (17) | 673 (16) | 2164 (20) | 369 (3) | 1963 (40) |
| **Residence of Client Sample** |  |  |  |  |  |
| Inside Facility Catchment Area | 24099 (78) | 3113 (73) | 8899 (80) | 8072 (75) | 4015 (81) |
| Outside Catchment Area | 7006 (22) | 1160 (27) | 2216 (20) | 2706 (25) | 924 (19) |
| More than 1 hour outside (far-outside) | 4677 (15) | 891 (21) | 1635 (15) | 1664 (15) | 487 (10) |

Abbreviations -ART: Antiretroviral Therapy; HVL: high viral load; IIT: interruption in treatment

Overall, 23% of clients resided outside their facility catchment area and 15% lived “far outside-catchment”. Outside-catchment residence was highest among general ART clients (27%) and lowest among NHIV+ clients (19%). The same pattern held for living far outside-catchment (ART cohort 21%, IIT 15%, HVL 15%, NHIV+ 10%; Figure 1).

In adjusted models, all adverse HIV outcome cohorts were about 20% less likely than the general ART cohort to live outside the facility catchment area (NHIV+: aRR 0.79, 95% CI 0.73–0.85; IIT: aRR 0.89, 95% CI 0.84–0.94; HLV: aRR 0.73, 95% CI 0.69–0.78). The association was stronger for living far outside-catchment (NHIV+ aRR 0.69, 95% CI 0.62–0.76; IIT aRR 0.68(95% CI 0.64–0.73); HVL: aRR 0.71(95% CI 0.66–0.76)) (Table 2b).

**Table 2.** Adjusted associations with residing outside the facility catchment area, by HIV outcome cohort.

| **Predictor** | **HIV outcome cohort — adjusted rate ratio (95% CI)** |  |  |  |
|  | **General ART<br>(N=4,273)** | **HVL<br>(N=11,115)** | **IIT<br>(N=10,778)** | **New HIV+<br>(N=4,939)** |
|---|---|---|---|---|
| **A. Outside catchment area (vs. inside catchment)** |  |  |  |  |
| HIV outcome cohort (vs. general ART)† |  | 0.73 (0.69–0.78) | 0.89 (0.84–0.94) | 0.79 (0.73–0.85) |
| ***Age group (vs. 15–24)‡*** |  |  |  |  |
| 25–49 | 1.30 (1.07–1.57) | 0.99 (0.87–1.12) | 0.99 (0.89–1.09) | 1.02 (0.89–1.16) |
| 50 and over | 1.31 (1.06–1.61) | 0.97 (0.84–1.11) | 1.01 (0.90–1.15) | 0.99 (0.79–1.25) |
| ***Sex (vs. female)‡*** |  |  |  |  |
| Male | 1.09 (0.98–1.21) | 1.24 (1.15–1.34) | 1.09 (1.02–1.16) | 1.08 (0.96–1.21) |
| ***Facility location (vs. rural)‡*** |  |  |  |  |
| Peri-urban | 0.81 (0.73–0.91) | 0.36 (0.33–0.40) | 0.58 (0.55–0.63) | 0.82 (0.73–0.91) |
| Urban | 0.96 (0.84–1.11) | 0.75 (0.68–0.82) | 0.43 (0.33–0.56) | 0.02 (0.01–0.04) |
| **B. Far Outside — ≥ 1 hour outside catchment (vs. within one hour or inside)** |  |  |  |  |
| HIV outcome cohort (vs. general ART)† |  | 0.71 (0.66–0.76) | 0.68 (0.64–0.73) | 0.69 (0.62–0.76) |
| ***Age group (vs. 15–24)‡*** |  |  |  |  |
| 25–49 | 1.25 (1.00–1.55) | 1.11 (0.95–1.29) | 1.11 (0.96–1.28) | 1.04 (0.85–1.27) |
| 50 and over | 1.29 (1.02–1.63) | 1.11 (0.94–1.32) | 1.32 (1.12–1.56) | 1.34 (0.98–1.82) |
| ***Sex (vs. female)‡*** |  |  |  |  |
| Male | 1.13 (1.00–1.27) | 1.32 (1.21–1.44) | 1.03 (0.95–1.13) | 1.07 (0.91–1.27) |
| ***Facility location (vs. rural)‡*** |  |  |  |  |
| Peri-urban | 0.83 (0.73–0.93) | 0.35 (0.31–0.39) | 0.30 (0.27–0.33) | 0.38 (0.32–0.45) |
| Urban | 0.21 (0.15–0.30) | 0.03 (0.02–0.05) | 0.26 (0.18–0.39) | 0.004 (0.001–0.02) |

*aRR, adjusted rate ratio; CI, confidence interval; ART, antiretroviral therapy; VL, viral load; IIT, interruption in treatment; HIV+, new HIV diagnosis.*
*† Between-cohort comparison from a single model with HIV outcome cohort as the predictor (reference: general ART cohort), adjusted for age, sex, and facility location.*
*‡ Within-cohort associations from models run separately for each cohort, each adjusted for age, sex, and facility location.*
*Panel A models outside- vs inside-catchment residence; Panel B models long-distance (>1 hour) residence vs all closer residence. All estimates adjusted for age, sex, and facility location.*

Within the general ART cohort, older clients were more likely to live outside catchment than clients under 25 (ages 25-49: aRR 1.30(95% CI 1.07–1.57; ages 50+: aRR 1.31(95% CI 1.06– 1.61)). Within adverse HIV-outcomes cohorts, age had no association with living outside catchment (aRRs: 0.97-1.02(95%CI: 0.84-1.11)) (Table 2a). For far outside catchment, age was associated only within the general ART cohort (ages 25-49: aRR 1.25(95% CI 1.00–1.55; ages 50+: aRR 1.29(95% CI 1.02–1.613)), and the 50+ age group within the ITT cohort (aRR: 1.32,(95%CI: 1.12-1.56)) had significant associations (Table 2b).

Across all cohorts, males were more likely to live outside catchment, with the HVL cohort showing the largest sex difference (aRR: 1.24(95% CI 1.15–1.34), and NHIV+ the lowest (aRR: 1.08(95% CI 0.96–1.21) (Table 2, Panel A). Associations were similar for far outside-catchment, with the HVL cohort again experiencing the largest magnitude of association (aRR: 1.32(95%CI: 1.21-1.44)).

Compared to rural facilities, clients accessing care at peri-urban and urban facilities were substantially less likely to live outside catchment, with adjusted rate ratios varying from 0.36 (95% CI: 0.33–0.40) in the HVL cohort to 0.82 in the NHIV+ cohort (95% CI: 0.73-0.91) for peri-urban and from 0.02 (95% CI: 0.01-0.04) in the NHIV+ cohort to 0.96 (95% CI: 0.84-1.11) in the ART cohort for urban clients (Table 2 Panel A). Similar and stronger associations were again observed for far outside-catchment, most markedly NHIV+ clients diagnosed at urban facilities were strongly and significantly less likely to live outside catchment (aRR 0.004(95% CI: 0.001, 0.02)) (Table 2 Panel B).

## Discussion

Among ART clients at 13 Malawian facilities, nearly one-quarter lived outside the catchment area of the facility where they accessed HIV care, and 15% lived more than one hour beyond the catchment border. Outside-catchment residence was highest among general ART clients (27%), and lower among newly diagnosed clients, those with interruptions to treatment, or with unsuppressed viral load. Attending a rural facility was strongly associated with living outside- and far outside-catchment across client groups, and male sex associated with outside-catchment among HVL clients.

While different from our initial hypotheses, several mechanisms may explain why clients with adverse outcomes were less likely to reside outside the catchment of their service facility. First, newly diagnosed clients are frequently identified while using other services—antenatal, inpatient, outpatient, or partner testing(8–10), which are frequented locally(11). The lower likelihood of living outside catchment for patients experiencing treatment interruption or viral nonsuppression contrasts extensive literature showing distance and transport as a barrier to lower ART coverage and poorer continuity(6,12–15). Our findings may instead reflect that distance from the home facility is not an imposed barrier but a choice to bypass a nearer facility—often to protect privacy or avoid stigma (1,6). That choice may self-select clients with greater socioeconomic means and agency, whose ability to travel also make them less likely to experience IIT(16), though we did not measure socioeconomic status directly.

The observed pattern of general ART clients being more likely to live outside facility catchment may also reflect the historical context of ART scale-up. The general ART cohort were older than IIT or newly diagnosed clients (Table 1) and have likely been in care longer, as IIT and attrition concentrate earlier in treatment(17). Many may have initiated ART during periods when access was more centralized at larger facilities. Before the 2011 rollout of universal ART for pregnant and breastfeeding women (Option B+), ART was concentrated at around 300 larger facilities nationally, expanding to over 800 as services decentralized to antenatal and health-center settings(18). After decentralization, some established clients may still prefer to continue care at their original facility rather than transferring to a closer facility.

Setting of the health facility was the strongest correlate of catchment residence. Urban and peri-urban areas have high population density and short travel times. Unlike rural areas, clients’ may choose an alternate facility that is sufficiently near their area of residence and convenient, while still out of catchment (3,11). Future studies should assess whether this urban association holds elsewhere and, if so, whether assumptions behind community HIV estimates should be tailored to facility urbanicity. Further, rural facilities may require intentionally different outreach strategies to reach clients living outside-catchment area.

Patterns of client residency affect how routine facility data are interpreted and used for monitoring local disease burden and health needs. Health-facility catchment may be the finest resolution at which such indicators can be practically measured rather than modelled(5). When roughly one in four clients lives outside catchment, community-based estimates using routine facility data misattribute a meaningful share of clients unless this mismatch is measured and accounted for.

Community outreach can often still reach clients living moderately outside a facility’s catchment, but those living more than an hour away are largely inaccessible to routine follow-up. Distance barriers to care are well documented(6,12,14). Distinguishing outside- from far outside-catchment clients therefore shows which people programs can realistically reach, and which require different outreach or resource-allocation strategies.

This study has several limitations. We were unable to obtain data for all adverse events from some sites due to a stop work order issued during data collection in early 2025. We relied on routine medical records which had variable completeness, and catchment areas were defined pragmatically from facility managers’ Group Village Head lists in the absence of official delineations. Distance beyond catchment was categorised with input from community health workers rather than measured by village geolocation, which may introduce misclassification. Urbanicity was focused on, limiting effects from potential clustering of catchment from each facility. We lacked information about why clients attended a non-local facility, or whether they had relocated after diagnosis. The adverse-outcome and general-ART groups were identified differently—all clients with a documented adverse outcome versus the first 350 routine clients per facility—and facilities were purposively selected Partners in Hope-supported sites, both which may limit generalisability. Nearly 25% ART clients resided outside the catchment of the facility where they received HIV care, and one in seven lived far-outside. This informs interpreting facility-based data as a proxy for the surrounding community, allocating health resources, and designing outreach to reach clients who need community-based care support.

## Data Availability

All data produced in the present study are available upon reasonable request to the authors

## Acknowledgements

We are grateful to Joseph Njala and health facility staff who assisted accessing data and identifying clients far outside catchment area. We are grateful to the larger team at Division of HIV/AIDS and National AIDS Commission for iterative feedback on manuscript.

## References

1. Domapielle MK, Abugbila SZ, Kala M. Bypassing primary antiretroviral therapy centres in Sub-Saharan Africa: An integrative review of the theoretical and empirical literature. J Virus Erad. 2024 Dec 1;10(4). doi:10.1016/j.jve.2024.100580

2. Fonner VA, Geurkink D, Chiwanga F, Amiri I, Likindikoki S. Long-Distance Travel for HIV-Related Care-Burden or Choice?: A Mixed Methods Study in Tanzania. AIDS Behav. 2021 Jul 1;25(7):2071–83. doi:10.1007/S10461-020-03136-1 PubMed PMID: 33415657.

3. Billioux VG, Grabowski MK, Ssekasanvu J, Reynolds SJ, Berman A, Bazaale J, et al. HIV viral suppression and geospatial patterns of HIV antiretroviral therapy treatment facility use in Rakai, Uganda. AIDS. 2018 Mar 27;32(6):819–24. doi:10.1097/QAD.0000000000001761 PubMed PMID: 29369167.

4. Houben RMGJ, Van Boeckel TP, Mwinuka V, Mzumara P, Branson K, Linard C, et al. Monitoring the impact of decentralised chronic care services on patient travel time in rural Africa - methods and results in Northern Malawi. Int J Health Geogr. 2012 Nov 15;11:49. doi:10.1186/1476-072X-11-49 PubMed PMID: 23153311.

5. Eaton JW, Dwyer-Lindgren L, Gutreuter S, O’Driscoll M, Stevens O, Bajaj S, et al. Naomi: a new modelling tool for estimating HIV epidemic indicators at the district level in sub-Saharan Africa. J Int AIDS Soc. 2021 Sep 1;24(S5):e25788. doi:10.1002/JIA2.25788;PAGE:STRING:ARTICLE/CHAPTER PubMed PMID: 34546657.

6. Lankowski AJ, Siedner MJ, Bangsberg DR, Tsai AC. Impact of geographic and transportation-related barriers on HIV-outcomes in sub-Saharan Africa: a systematic review. AIDS Behav. 2014;18(7):1199–223. doi:10.1007/S10461-014-0729-8 PubMed PMID: 24563115.

7. R Core Team. _R: A Language and Environment for Statistical Computing_< https://www.Rproject.org>. Vienna, Austria: R Foundation for Statistical Computing; 2024.

8. Id LM, Corbett EL, Feasey HRA, Kamchedzera W, Khundi M, Lalloo Id DG, et al. Provider-initiated HIV testing and TB screening in the era of universal coverage: Are the right people being reached? A cohort study in Blantyre, Malawi [Internet]. 2020. doi:10.1371/journal.pone.0236407

9. LaCourse SM, Chester FM, Matoga M, Munthali C, Nsona D, Haac B, et al. Implementation of routine counselor-initiated opt-out HIV testing on the adult medical ward at Kamuzu Central Hospital, Lilongwe, Malawi. J Acquir Immune Defic Syndr. 2015 May 1;69(1):e31. doi:10.1097/QAI.0000000000000542 PubMed PMID: 25622063.

10. Ahmed S, Schwarz M, Flick RJ, Rees CA, Harawa M, Simon K, et al. Lost opportunities to identify and treat HIV-positive patients: Results from a baseline assessment of provider-initiated HIV testing and counselling (PITC) in Malawi. Tropical Medicine and International Health. 2016 Apr 1;21(4):479–85. doi:10.1111/TMI.12671;PAGE:STRING:ARTICLE/CHAPTER PubMed PMID: 26806378.

11. Kalonde PK, Tsoka O, Chiepa B, Baluwa C, Nkolokosa C, Mategula D, et al. Mapping and quantifying travel time to define health facility catchment areas in Blantyre city in Malawi. Communications Medicine. 2025 Dec 1;5(1):227. doi:10.1038/S43856-025-00845-3 PubMed PMID: 40500310.

12. Palk L, Okano JT, Dullie L, Blower S. Travel-time, bikes, and HIV elimination in Malawi: a geospatial modeling analysis. Lancet Glob Health. 2020 Dec 1;8(12):e1555. doi:10.1016/S2214-109X(20)30351-X PubMed PMID: 33220218.

13. Camlin CS, Cassels S, Seeley J. Bringing population mobility into focus to achieve HIV prevention goals. J Int AIDS Soc. 2018 Jul 1;21(Suppl 4):e25136. doi:10.1002/JIA2.25136 PubMed PMID: 30027588.

14. Bilinski A, Birru E, Peckarsky M, Herce M, Kalanga N, Neumann C, et al. Distance to care, enrollment and loss to follow-up of HIV patients during decentralization of antiretroviral therapy in Neno District, Malawi: A retrospective cohort study. PLoS One. 2017 Oct 1;12(10):e0185699. doi:10.1371/JOURNAL.PONE.0185699 PubMed PMID: 28973035.

15. Thorp M, Ayieko J, Hoffman RM, Balakasi K, Camlin CS, Dovel K. Mobility and HIV care engagement: a research agenda. J Int AIDS Soc. 2023 Mar 1;26(3). doi:10.1002/JIA2.26058 PubMed PMID: 36943731.

16. Frijters EM, Hermans LE, Wensing AMJ, Devillé WLJM, Tempelman HA, De Wit JBF. Risk factors for loss to follow-up from antiretroviral therapy programmes in low-income and middle-income countries. AIDS. 2020 Jul 15;34(9):1261–88. doi:10.1097/QAD.0000000000002523 PubMed PMID: 32287056.

17. Fox MP, Rosen S. Patient retention in antiretroviral therapy programs up to three years on treatment in sub-Saharan Africa, 2007-2009: systematic review. Trop Med Int Health. 2010 Jun;15 Suppl 1(s1):1–15. doi:10.1111/J.1365-3156.2010.02508.X PubMed PMID: 20586956.

18. Chimbwandira F, Mhango E, Makombe S, Midiani D, Mwansambo C, Njala J, et al. Impact of an Innovative Approach to Prevent Mother-to-Child Transmission of HIV — Malawi, July 2011–September 2012. 2013 Mar 1;62(8):148. PubMed PMID: 23446514.

